# The Rise in Depression During Medical Internship is Not Explained by Fatigue and is Closely Linked to Anxiety

**DOI:** 10.64898/2026.12.19.26370977

**Authors:** Tam Nguyen, Sofia Ivoska, Siwon Bae, Sissi Wen, Aarush Katta, Mateo Parra, Noah St. Clair

## Abstract

Despite how common depression is among medical interns, there is still a lack of understanding of how individual depressive symptoms evolve during training or identifying early indicators that precede elevated risk. To help bridge this gap, we analyzed longitudinal survey data from the Intern Health Study (up to 26,316 interns across 92,630 surveys from 2007 to 2023) to characterize the direction of depressive and anxiety symptoms across the first year of residency. Positive depression screening rates (PHQ-9 ≥ 10) nearly quadrupled from 4.8% before internship to 18.4% at month 3, which peaked at 20.5% at month 6 before leveling off through month 12. Importantly, this trend remained virtually unchanged after excluding tiredness and sleep variables from the PHQ-9 (20.3% at month 6), suggesting that the increase is not explained by physical exhaustion alone. Additionally, depression and anxiety scores correlated strongly at month 6 (r = 0.73), and interns who screened positive for anxiety at month 3 (GAD-7 ≥ 10) had nearly twice the adjusted odds of subsequently screening positive for depression later in the year (49.3% vs. 19.9%). By identifying this early three-month escalation window and the prospective link with anxiety, these findings potentially contribute to constructing a framework for, when, and how targeted mental health support can best reach at-risk interns.

## Introduction

This study focuses on the longitudinal co-evolution of anxiety and depressive symptoms during the first year of medical residency. The first year of residency is a time of significant stress, with widespread disturbance to sleep patterns and high volumes of patient care (Sen, 2026). Despite an established increase in levels of medical staff mental health burden, there is uncertainty about whether the observed increases in baseline-adjusted Patient Health Questionnaire (PHQ-9) values indicate true underlying mood disorder or simply physical depletion (Kroenke et al., 2001; Mata et al., 2015). Additionally, despite marked concurrent associations between the Generalized Anxiety Disorder questionnaire (GAD-7) and PHQ-9, little is known about the relationship between anxiety at this stage and later development of depressive symptoms (Spitzer et al., 2006).

To address these gaps, we utilize prospective longitudinal data from the Intern Health Study to characterize the emergence of anxiety and depressive symptoms across the first year of medical residency. Specifically, the present study sought to investigate (1) the temporal development of depressive symptoms; (2) whether the excess in positive depression screens is robust to the exclusion of fatigue-related items; (3) the prospective association between early anxiety and later depressive symptoms. Ultimately, our broader aim was to inform preventive interventions for medical interns at elevated depression risk.

## Methods

### Data and sample

We used the Intern Health Study public-use data (ICPSR Study 129225; Sen, 2026), a prospective cohort of US first-year residents from 2007 to 2023. Interns completed web-based surveys about two months before internship and at months 3, 6, 9, and 12. We included all surveys with complete PHQ-9 responses: 92,630 surveys from 26,316 interns. The GAD-7 was administered only in the 2012-2018 and 2021-2023 cohorts. Analyses involving anxiety were therefore restricted to those cohorts (67,908 surveys from 19,153 interns).

### Measures

Depressive symptoms were measured with the PHQ-9 (range 0-27; Kroenke et al., 2001) and anxiety symptoms with the GAD-7 (range 0-21; Spitzer et al., 2006). A score of 10 or higher on either scale was considered screen positive. An individual PHQ-9 symptom was considered present if it was endorsed on more than half the days (item score ≥ 2).

### Statistical analysis

Among interns with complete PHQ-9 responses both before internship and at month 6 (n = 16,494), we calculated the change in the prevalence of each symptom. Each change was tested with an exact McNemar test, Bonferroni-corrected for nine comparisons (Fig. 1). To assess whether the rise in depression was driven by fatigue, we constructed a seven-item score that excluded the tiredness and sleep items. Its cutoff (≥ 7) was chosen so that pre-internship screen-positive rates matched those of the full PHQ-9 (4.7% vs 4.8%). We then compared screen-positive rates on the two measures at each wave (Fig. 2). To examine whether early anxiety predicted later depression, we included interns who did not screen positive for depression at month 3 and had at least one later PHQ-9 (n = 10,476). New depression was defined as PHQ-9 ≥ 10 at month 6, 9, or 12. We compared new depression between interns with and without anxiety at month 3 (GAD-7 ≥ 10) using a chi-square test. The odds ratio was estimated by logistic regression adjusting for the month-3 PHQ-9 score (Fig. 3). We estimated the correlation between PHQ-9 and GAD-7 scores at month 6 with Pearson’s correlation coefficient (Fig. 4). We also plotted the proportion screening positive for depression at each follow-up and the cumulative proportion with a positive depression screen since month 3, grouped by month-3 anxiety status (Fig. 5).

**Figure 1.**
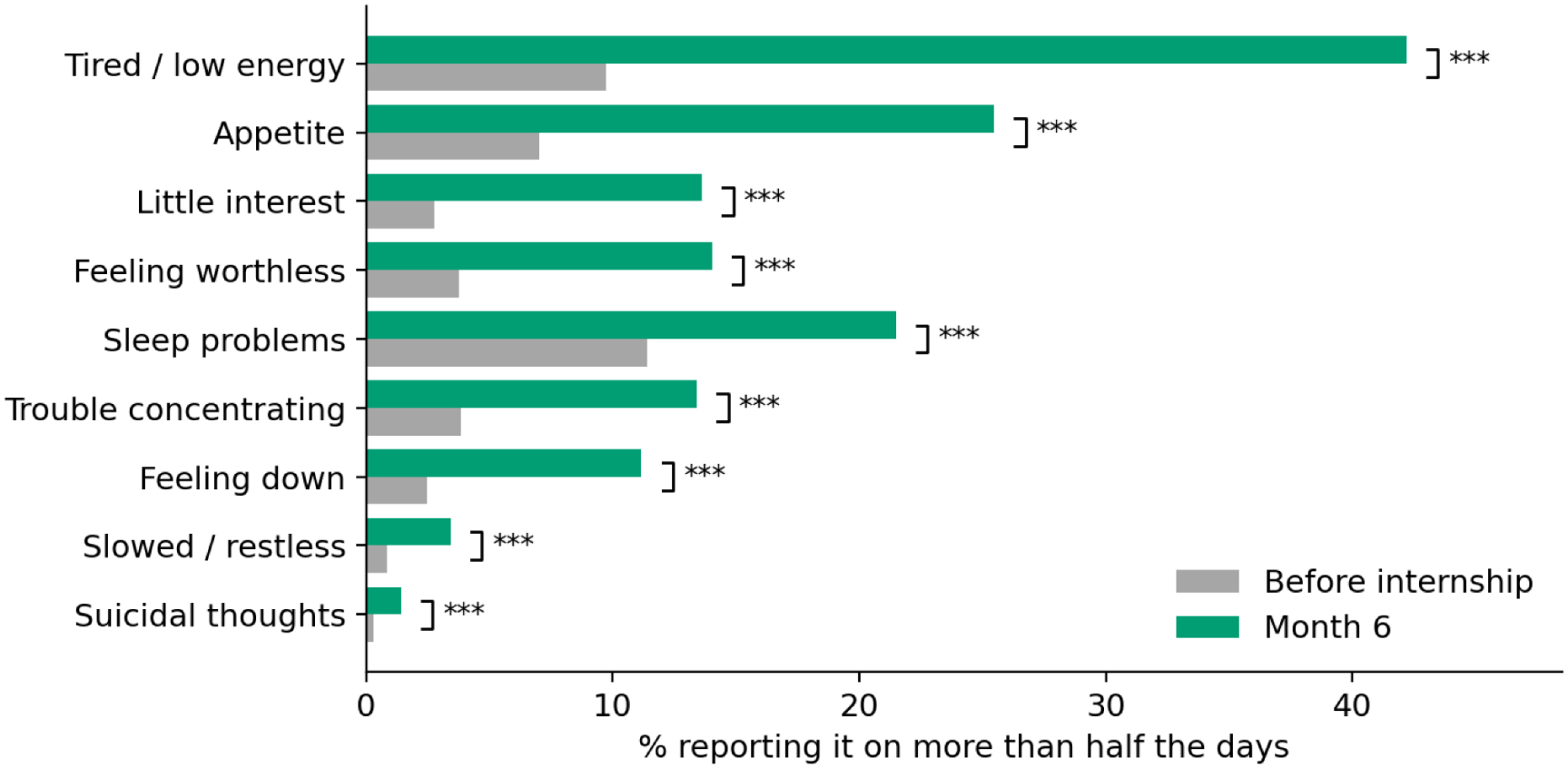
Every depression symptom became more common during internship. Percentage of interns reporting each PHQ-9 symptom on more than half the days before internship (gray) and at month 6 (green). Tiredness/low energy rose the most (+32.4), followed by appetite changes (+18.4). Little interest, feeling worthless, sleep problems, trouble concentrating and feeling down each rose by 9-11 points. Slowed/restless movement (+2.6) and suicidal thoughts (+1.1) rose the least. Every increase was statistically significant (exact McNemar test, Bonferroni-corrected for 9 symptoms, p <.001). n = 16,494 interns who completed surveys both before internship and at month 6, 2007-2023.

**Figure 2.**
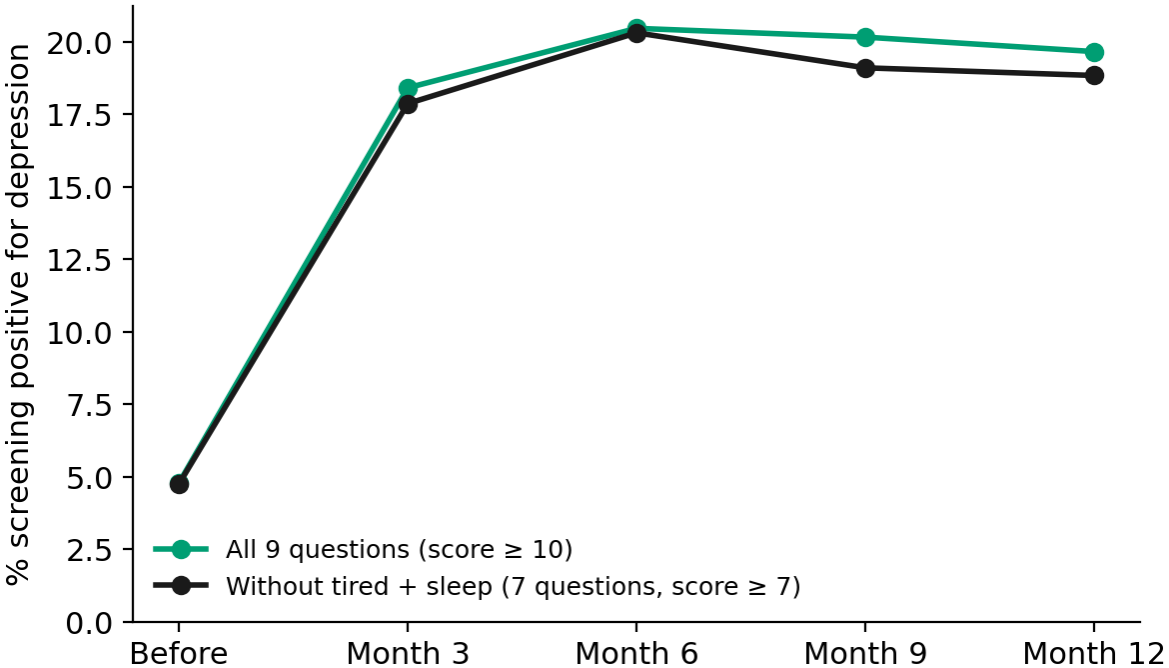
The rise in depression does not depend on fatigue. Percentage of interns screening positive for depression before internship and at months 3, 6, 9 and 12. The green line uses all nine PHQ-9 questions (score ≥ 10). The black line uses the seven questions left after removing tiredness and sleep (score ≥ 7). The 7-question cutoff was chosen so both measures flag the same share of interns before internship (4.8% vs 4.7%). The lines stayed nearly identical all year (month 6: 20.5% vs 20.3%), so the rise in depression is not driven by fatigue-related symptoms. n = 92,630 surveys from 26,316 interns, 2007-2023.

**Figure 3.**
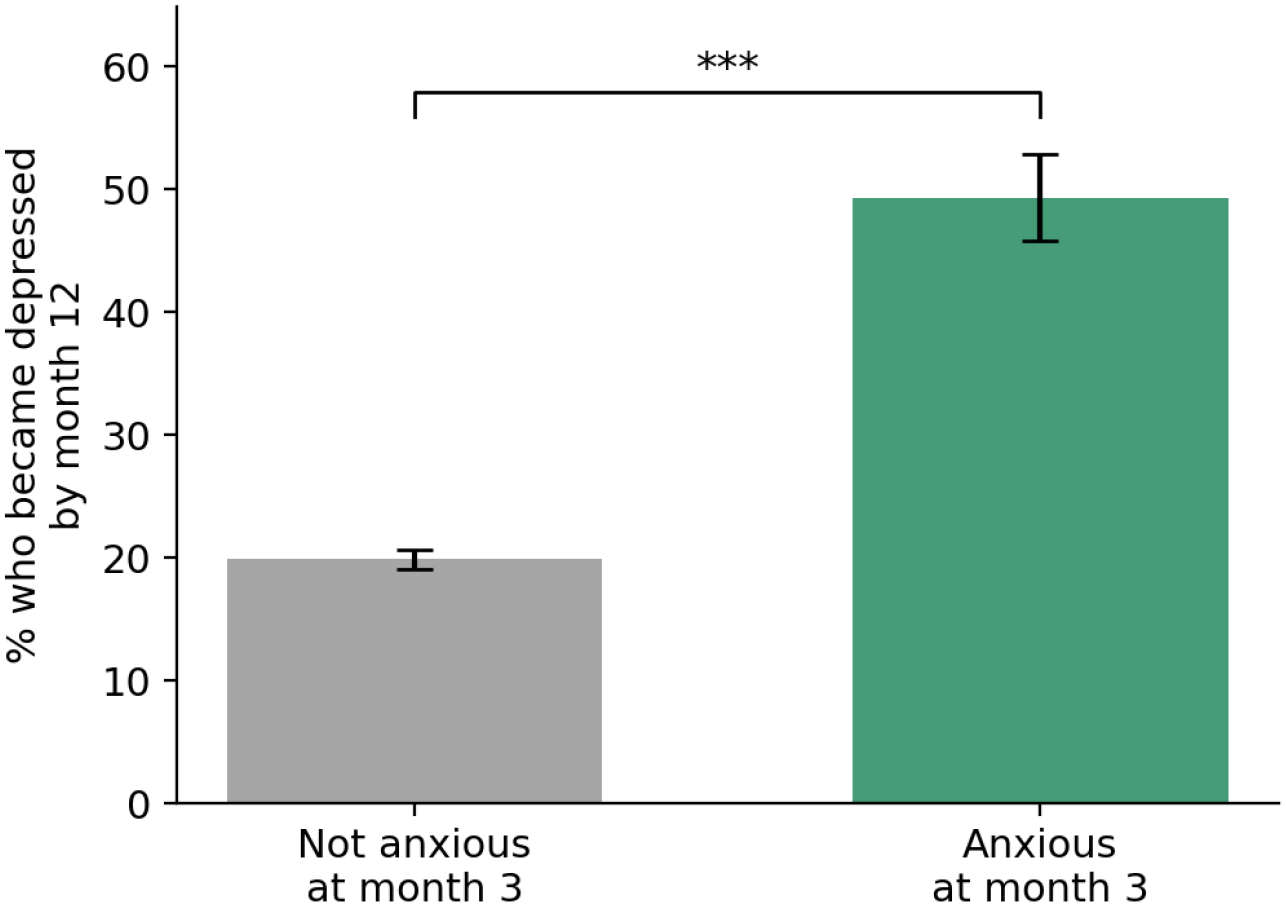
Interns who were anxious at month 3 were more likely to become depressed. Among interns who were not depressed at month 3 (PHQ-9 < 10), this shows the percentage who became depressed (PHQ-9 ≥ 10) at month 6, 9 or 12. Interns are grouped by anxiety at month 3: not anxious (GAD-7 < 10; grey) or anxious (GAD-7 ≥ 10; green). 49.3% of anxious interns became depressed vs 19.9% of non-anxious interns (χ^2^ test, ***p <.001). After accounting for month-3 depression scores, the odds ratio was 1.96 (95% CI 1.66-2.30). Error bars are 95% confidence intervals. n = 10,476 interns, 2012-2018 and 2021-2023.

**Figure 4.**
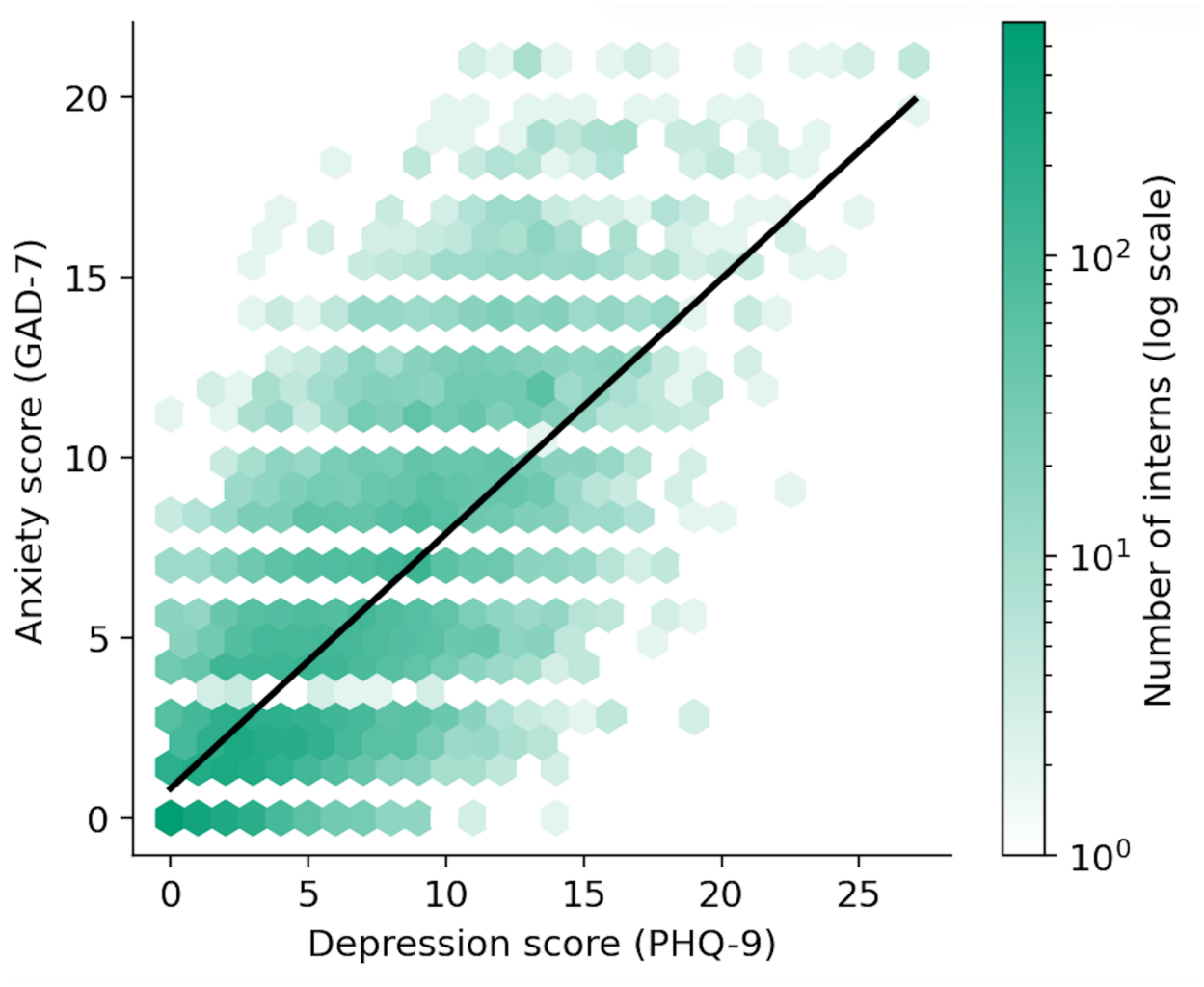
Depression and anxiety scores are strongly correlated. Joint distribution of depression (PHQ-9, 0-27) and anxiety (GAD-7, 0-21) scores at month 6. Each hexagon covers a range of score combinations, and darker green means more interns (log scale). Most interns cluster at low scores on both. The black line is the ordinary least-squares fit (r = 0.73). n = 12,540 interns, 2012-2018 and 2021-2023.

**Figure 5.**
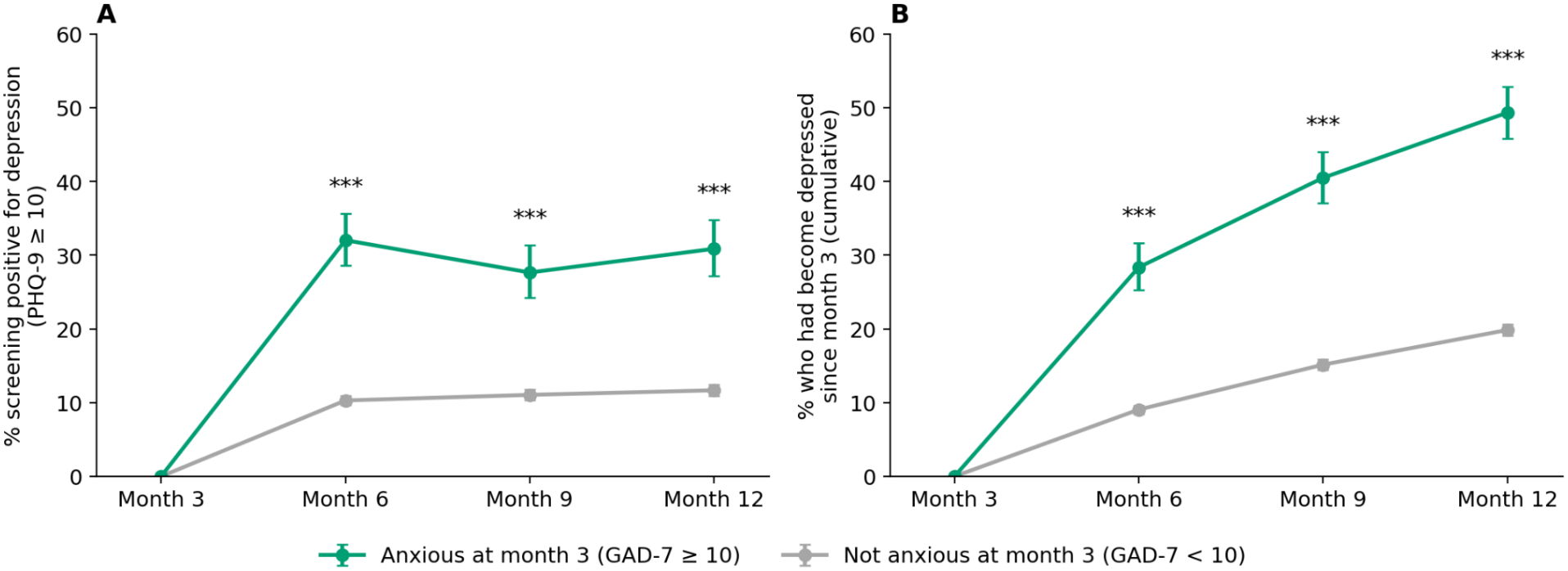
Depression screening trajectories according to anxiety status at month 3. (A) Percentage of interns screening positive for depression (PHQ-9 ≥ 10) at each follow-up. (B) Cumulative percentage with a positive depression screen since month 3. Green denotes interns screening positive for anxiety at month 3 (GAD-7 ≥ 10); gray denotes interns screening negative for anxiety (GAD-7 < 10). The plotted groups initially screened negative for depression at month 3.

## Results

Symptoms of little interest, feeling worthless, sleep problems, trouble concentrating, and feeling down fell under a similar increase in percentage of roughly 10%. Remarks of tiredness and low energy have the largest jump since the beginning of internship. Core mood factors and behavioral symptoms also evidently rise. The middle five factors notably all increase by a comparable margin of 9 to 11 percentage points. This uniform rise indicates that interns experience an extensive, simultaneous aggravation across both physical and psychological facets rather than a single form of exhaustion.

This indicates that the rise in positive depression screens is not driven by the tiredness and sleep items.

Among interns who were not depressed at month 3, 49.3% of those who screened positive for anxiety (GAD-7 ≥ 10) went on to screen positive for depression by month 12, compared with 19.9% of those who did not. This difference was statistically significant (p <.001), suggesting a strong association between early anxiety and the subsequent development of depressive symptoms.

Depression screening trajectories also differed by month-3 anxiety status (Fig. 5). Among interns who screened negative for depression at month 3, those who screened positive for anxiety at that assessment had a higher proportion of positive depression screens at months 6, 9, and 12 than interns without elevated anxiety (Fig. 5A). Although the proportion screening positive at individual follow-ups was relatively stable after month 6, the cumulative proportion with a positive depression screen continued to increase through month 12 (Fig. 5B). The persistent separation between the two groups highlights the association of early anxiety with subsequent depressive symptoms across the remainder of the internship year.

## Discussion

The various results demonstrate that the substantial rise in positive depression screens during medical internship is not merely a reflection of extensive physical exhaustion or sleep deprivation. Data in Figure 1 showed that tiredness and low energy (+32.4 percentage points) and appetite changes (+18.4 percentage points) demonstrated the steepest absolute increases by month 6, yet every symptom on the PHQ-9 became significantly more common. The cognitive symptoms, including little interest, feelings of worthlessness, feeling down and trouble concentrating each rose uniformly by 9 to 11 percentage points. Consistent with prior Intern Health Study findings showing that residency stress increased all nine depressive symptoms while impacting individual symptoms differently (Fried et al., 2015), these uniform gains indicate an extensive, simultaneous overlap across both physical and psychological domains. Importantly, the initial drastic surge in self-reported tiredness and low energy cannot entirely explain the overall depression results, because correcting for fatigue and sleep disturbances by removing those two items from the PHQ-9 reproduces nearly the same consistency and direction of positive depression screens across the entire year, reaching 20.3% at month 6 compared to 20.5% with the full nine-item scale (Figure 2). Although short sleep and sleep disturbances remain important risk factors for mood deterioration during training (Kalmbach et al., 2017), the persistence of elevated screening rates even after excluding fatigue and sleep-related items confirms that the observed surge reflects a genuine psychological mood disturbance rather than fatigue alone.

Additional findings into the relationship between anxiety and depression indicates that early anxiety is closely linked to subsequent depressive symptoms. Data gathered from interns who did not screen positive for depression at month 3 showed that those experiencing elevated anxiety (GAD-7 ≥ 10) were about 2.5 times as likely to develop positive depression screens later in the year compared to non-anxious peers (49.3% vs. 19.9%; adjusted OR 1.96; Figure 3). At month 6, PHQ-9 and GAD-7 scores also exhibited a strong positive correlation (r = 0.73), with most interns clustering at lower scores while a smaller subset drove elevated symptom combinations (Figure 4; Guille et al., 2014). As stated in research from longitudinal meta-analyses on mood disorder, anxiety and depression act as bidirectional risk factors for one another (Jacobson & Newman, 2017), while sleep disruption during internship can further amplify both anxiety and mood vulnerability (Kalmbach et al., 2019). This suggests that elevated anxiety at month 3 serves as a reliable prospective warning sign for later depression.

Figure 5 extends the findings in Figure 3 by showing the timing of subsequent positive depression screens. The higher screening rates at each follow-up among interns with early anxiety persisted to month 12, and the cumulative proportion continued to increase. These patterns support the value of early anxiety as a prospective risk indicator, although the observational trajectories cannot establish reciprocal causation between anxiety and depression.

## Limitations

The study is observational, which implies that one cannot completely conclude that anxiety causes depression or that internship itself causes the rise in symptoms. The PHQ-9 and GAD-7 are screening instruments and a positive screen is not a clinical diagnosis, underlying the need to approach the results from a non-clinical perspective. The seven-item cutoff was chosen to match baseline screening rates, so it is a sensitivity analysis rather than a validated measure, and the PHQ-9 and GAD-7 share some content, which could inflate their correlation. Additionally, participation in repeated surveys may be selective, and interns who are more distressed may be more or less likely to respond. The self-report system as a whole can also be biased by recent experiences (Horwitz et al., 2023), and findings from U.S. interns may not be generalizable to other countries or environments. In addition, with surveys only before internship and at months 3, 6, 9 and 12, we cannot discern any short-term changes in symptoms occurring between timepoints, nor can we determine if anxiety unequivocally came before the steep rise in depressive symptoms. Lastly, there are additional fixed and time-varying covariates which have not been accounted for, including but not limited to area of practice, number of working hours per week, pre-existing mental illness and individual characteristics (Sen, 2026).

## Conclusion

This study examined the relationship between anxiety and depressive symptoms during the first year of medical internship, with a particular focus on whether increases in depression could be explained by fatigue-related symptoms. Our findings suggest that depressive symptoms increase substantially during internship, with positive depression screens rising from 4.8% before internship to 18.4% by month 3. Of note, this trend remained nearly identical after excluding tiredness and sleep disturbances from the PHQ-9 measure, with screening rates of 20.5% and 20.3%, respectively, at month 6. Additionally, anxiety and depression exhibited a strong positive correlation (r = 0.73), and interns who screened positive for anxiety at month 3 had almost twice the adjusted odds of subsequently screening positive for depression (OR = 1.96, 95% CI: 1.66-2.30). Together, these observations suggest that the relationship between anxiety and depression extends beyond fatigue-related symptoms and that early anxiety may serve as an indicator of increased vulnerability to subsequent depressive symptoms. By examining these trends alongside a fatigue-adjusted measure of depression, this study offers a novel perspective on the psychological burden of medical internship that surpasses physical exhaustion alone. Future research should investigate whether this association persists when anxiety is directly correlated with fatigue-adjusted depression scores, as well as explore additional factors such as workload, sleep quality, and pre-existing mental health conditions. Further longitudinal investigation could also clarify the directionality of this relationship and whether early interventions targeting anxiety may help reduce the development or persistence of depressive symptoms among medical interns.

## Data Availability

This study used publicly available secondary data from the Intern Health Study (ICPSR Study 129225, Version 2). The data are available through the Inter-university Consortium for Political and Social Research (ICPSR) at https://doi.org/10.3886/E129225V2, subject to ICPSR's data access requirements and terms of use. All summary results generated in the present study are reported in the manuscript.

## Data availability

This study used secondary data from the Intern Health Study (ICPSR Study 129225, Version 2). The public-use dataset is available through ICPSR at https://www.icpsr.umich.edu/sites/icpsr/view/studies/129225/versions/V2.1 (DOI: 10.3886/E129225V2), subject to applicable access requirements and terms of use. Summary results are reported in the manuscript.

## Ethics

This study used existing public-use survey data from the Intern Health Study. No new participants were recruited and no new participant data were collected for this secondary analysis.

